# The genetic architecture of initial subjective effects of opioids and their relationship with opioid use disorder

**DOI:** 10.64898/2026.12.04.26369710

**Authors:** Jean Gonzalez, Shubham Saini, John Meredith, Laura Vilar-Ribó, Natasia Courchesne-Krak, Vinh Tran, Matthew McIntyre, Pierre Fontanillas, Keng-Han Lin, Katelyn K. Bond, Emily M. Rios, 23andMe Research Team, James MacKillop, Carla Marienfeld, Harriet de Wit, Abraham A. Palmer, Sandra Sanchez-Roige

**Affiliations:** Department of Psychiatry, University of California San Diego, La Jolla, CA, USA; 23andMe Research Institute, Palo Alto, CA, USA; Peter Boris Centre for Addictions Research, St. Joseph’s Healthcare Hamilton, Hamilton, ON, Canada; Department of Psychiatry and Behavioral Neurosciences, McMasters University, Hamilton, ON, Canada; Department of Psychiatry and Behavioral Neuroscience, University of Chicago, Chicago IL, USA; Institute for Genomic Medicine, University of California San Diego, La Jolla, CA, USA; Division of Genetic Medicine, Vanderbilt University Medical Center, Nashville, TN, USA

## Abstract

Millions of people receive prescriptions for opioid drugs each year, and a sizable fraction of these develop opioid use disorder (**OUD**). Initial subjective responses to prescription opioids such as euphoria, energized, or nausea, vary between individuals and may reflect biological differences affecting risk for OUD. However, the heritability and genetic architecture of these responses remains poorly understood. We conducted genome-wide association study (**GWAS**) analyses of initial positive and negative subjective responses to opioids in 169,268 23andMe Research Institute research-consented participants and evaluated their genetic relationships with OUD and other traits. Multi-ancestry GWAS of European-, Latin-, and African-like genetic ancestry individuals identified 13 loci, including a pleiotropic association with the missense variant in *OPRM1* (rs1799971, A118G), and variants near *CYP2D6* and *LRRIQ3*. There were significant genetic correlations in the European-like cohort between 3 of the 4 positive (“Like Overall,” “Euphoric,” “Energized”) and 1 of the 3 negative (“Itchy”) subjective effects and OUD (*r_g_*=0.47-0.77). These subjective effects also showed stronger genetic correlations with other substance use disorders (*r_g_*=0.41-0.77) compared to substance use traits (*r_g_*=0.18-0.40).

Genetic correlations with chronic pain were modest (*r_g_*=0.19-0.44), suggesting that the genetic sensitivity to the initial subjective effects of opioids are partially dissociable from pain. Polygenic scores (**PGS**) for 6 of the 8 subjective effects were associated with OUD and combining them with OUD PGS explained more variance (0.69-0.85%) than the OUD PGS alone (0.67%).

Together, these findings suggest that heritable differences in the subjective effects during initial opioid exposure captures a critical and easily measured component of OUD vulnerability.

## INTRODUCTION

The opioid overdose epidemic remains a major public health crisis worldwide (1).

Opioids are often first encountered in medical settings, after which a fraction of these individuals may develop opioid use disorder (**OUD**)(2). The stages that lead to OUD include initial use and transition to non-medical use with or without physiologic dependence; yet most genetic research to date has concentrated on OUD after it has developed (3–5). We and others have shown that OUD and related measures of problematic opioid use are heritable (3–6), and genome-wide association studies (**GWAS**) of these traits have begun to identify associated loci. However, comparatively little is known about initial exposure as a phenotype, which may provide important opportunities for prevention or early clinical intervention.

This is important because individuals at risk for developing OUD differ in their subjective initial response to opioids (7,8). In particular, experiences of euphoria have been shown to predate opioid misuse (9,10) and OUD (8). This is consistent with a large literature showing that sensitivity to both the positive (11,12) and negative (13) subjective effects of alcohol are risk factors for alcohol use disorder. Twin studies have demonstrated that subjective effects of opioids are heritable, but this evidence comes from small, selectively ascertained samples (14). No large-scale GWAS of the initial subjective effects of opioids have been conducted. Thus, the extent to which the genetic architecture of the subjective effects of opioids overlap with the development of OUD remains unknown.

To address these gaps, in partnership with the 23andMe Research Institute we collected a novel dataset from 169,268 research-consented participants who completed a retrospective online survey about their first experience with prescription opioids (8,15). Initial experiences included positive (“Euphoric”, “Energized”, “Normal”, and “Like Overall”) and negative (“Constipation”, “Nauseated”, and “Itchy”) responses, and analgesia (e.g., “Less Pain”). We used these data to perform ancestry-stratified GWAS and multi-ancestry meta-analysis of these 8 subjective effects in European-, African-, and Latin-like genetic ancestry groups. We then used gene-based analyses, tissue- and functional annotation, and drug-repositioning analyses to characterize the biological mechanisms and potential pharmacological relevance of these associations. We estimated genetic correlations with OUD and other substance use traits and local genetic correlations between each subjective effect and OUD. In an independent All of Us cohort, we tested whether polygenic scores (**PGS**)s for the subjective effects were associated with OUD and other clinical phenotypes. Finally, we used multi-trait analysis of GWAS (**MTAG**) to identify loci shared between subjective effects and OUD.

## RESULTS

### Cohort characteristics

Participants were asked to recall their subjective experience “When you first took an opioid pain medication, to what extent did you feel…”. The 8 subjective effects included 4 questions about positive effects (i.e. “Euphoric”, “Energized”, “Normal”, “Like the way they made you feel overall”), and 3 questions about negative effects (i.e., “Nauseated”, “Constipation”, “Itchy”) and 1 question about analgesia (i.e., “to what extent did you feel less pain?”). Response options included: “Not at all”, “Mildly”, “Moderately”, “Very much”, “Extremely”. The full survey has been previously described (15), and is summarized in **Table S1**. These questions were adapted from the Opioid Checklist (16), the Addiction Research Center Inventory (17), and the History of Opioid Medical Exposure (18). Full descriptive statistics are shown in **Table S2**.

We included 169,268 participants who were assigned to the European-, Latin-, or African-like genetic ancestry groups (**Table 1**). Of these participants, 11,169 (6.60%) self-reported OUD (**Table S1**). The cohort was 70.70% female, and the mean age at the time of survey was 52.92±0.04 years old (18-90 range). The mean age at first opioid use was 28.26±0.03 years old. Overall, 48.49% of participants had an estimated annual household income of more than $100,000 and 86.49% reported at least some college education.

**Table 1.** Demographic characteristics of participants assigned to the European-, Latin American-, and African American-like genetic ancestry groups.

| **Demographic** | **Category** | **Percent** |
|---|---|---|
| Female |  | 70.70% |
| Age, mean (SE) |  | 52.92 (0.04) |
| Age at first opioid use, mean (SE) |  | 28.36 (0.03) |
| Household income | Under USD 10,000 | 2.34% |
|  | USD 10,000-24,999 | 4.78% |
|  | USD 25,000-34,999 | 5.23% |
|  | USD 35,000-49,999 | 8.47% |
|  | USD 50,000-74,999 | 15.50% |
|  | USD 75,000-99,999 | 15.18% |
|  | USD 100,000-149,999 | 22.62% |
|  | USD 150,000-299,999 | 19.26% |
|  | USD 300,000 or more | 6.61% |
| Education | Less than High School | 1.36% |
|  | High School Diploma | 12.15% |
|  | Some College | 38.52% |
|  | Bachelor’s Degree | 26.07% |
|  | Advanced Degree | 21.90% |
| Relationship Status | Now Married | 58.28% |
|  | Never Married | 18.81% |
|  | Widowed | 4.17% |
|  | Divorced | 16.76% |
|  | Separated | 1.98% |

Percentages were calculated among participants with nonmissing data for the corresponding variable.

### Genome-wide association analyses, biological annotation, gene- and transcriptome-based analyses

After applying quality control (**Table S3**), we performed ancestry-stratified GWAS separately for each subjective effect (**Table S5**). Single nucleotide polymorphism (**SNP**)-based heritability estimates from Linkage disequilibrium score regression (**LDSC**) were all significantly different from zero in the European-like group (except for “Normal”). SNP-based heritability estimates in the Latin-like and African-like groups were not significantly different from zero (**Table S4**).

Results from each ancestry-specific GWAS are provided in **Table S5.** In the European-like cohort, we identified 15 genome-wide significant associations across 12 independent genomic loci for the 8 subjective effects (**Figure 1A**, **Tables S5-S6**).

**Figure 1.**
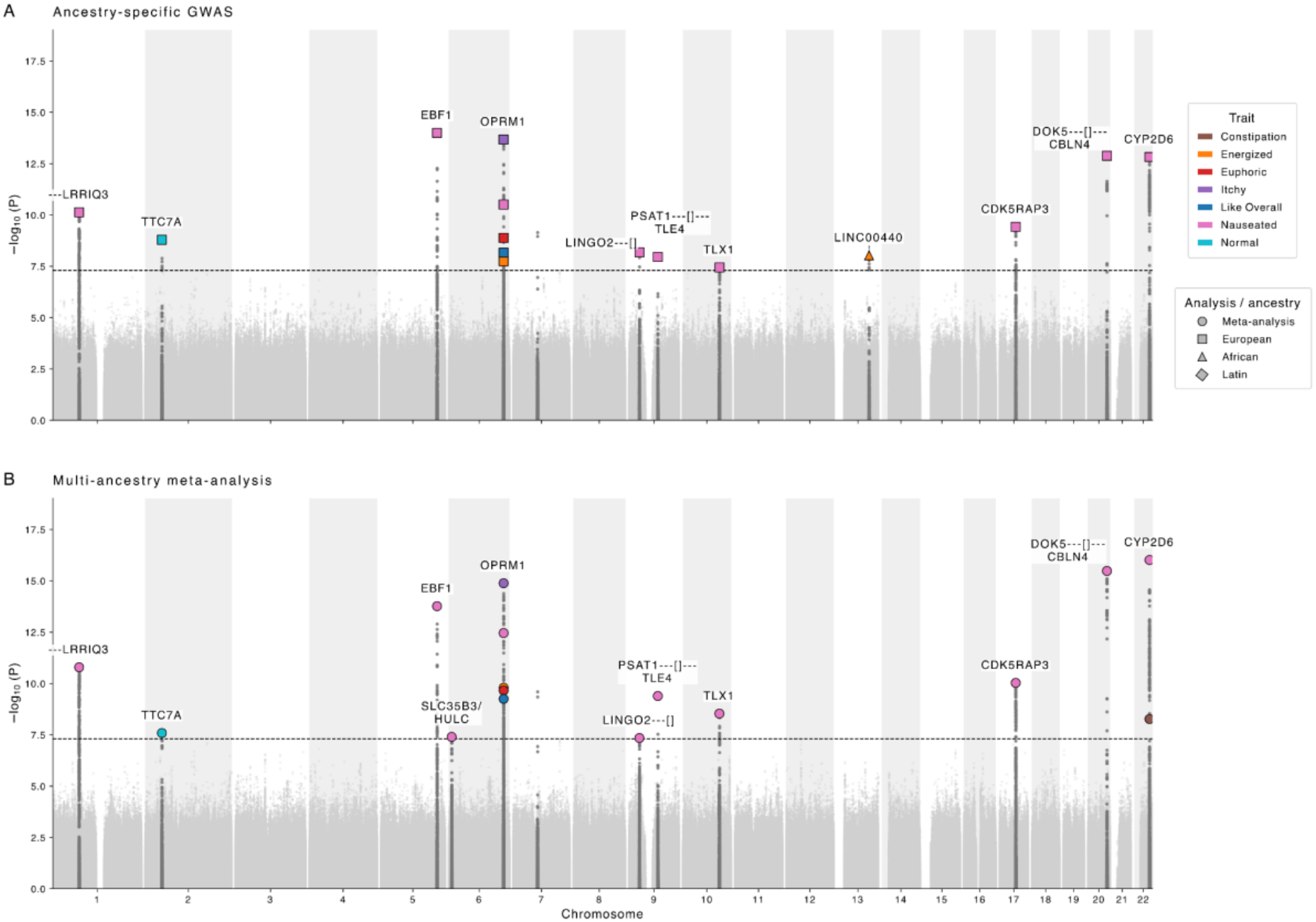
Ancestry-stratified and multi-ancestry genome-wide association results for initial opioid subjective effects. (**A**) Overlaid results from European-, Latin-, and African-like ancestry-specific genome-wide association studies (GWAS). (**B**) Results from fixed-effect inverse-variance-weighted meta-analyses across the three ancestry groups. Each point represents a variant-trait association, plotted by chromosomal position on the x-axis and -log_10_(p-value) on the y-axis. Colored markers highlight genome-wide significant lead variants, with colors indicating subjective effects and, in panel A, marker shapes indicating ancestry (circles, European-like; triangles, African-like; diamonds, Latin-like). The SNP being studied is represented by brackets [], and the dashes represent orders of magnitude (multiples of 10) for how close that SNP is to nearby genes. Gray points show the remaining associations. Selected loci are annotated with nearby genes. The dashed horizontal line indicates the genome-wide significance threshold (p-value<5.00E-08).

In the European-like cohort, 5 of the 8 subjective effects were associated with SNPs in or near the *OPRM1* gene (encoding the μ-opioid receptor) (**Figure 1A**). The missense variant rs1799971 (A118G), which has been associated with OUD in prior GWAS (**Table S7**), was the lead variant for “Euphoric” and “Nauseated” (p-value=1.30E-09, 1.00E-14, respectively). Three other traits also showed genome-wide significant associations near the *OPRM1* locus but at SNPs that were not in strong LD with rs1799971. Specifically, “Like Overall” (rs6936615; p-value=6.80E-09), "Energized” (rs111385418; p-value=1.80E-08) and “Itchy” (rs601509; p-value=2.10E-14). These three SNPs are in LD with one another and in high LD with rs9478500, which has also been previously implicated in OUD.(4) These results indicate that at least two independent loci near *OPRM1* are associated with the subjective effects of opioids and OUD.

For “Nauseated”, in addition to *OPRM1*, we detected 9 other genome-wide significant associations (**Table S5**). Notably, there was a significant association near to *LRRIQ3* (rs11210274, p-value=7.40E-11), which has been previously associated with problematic opioid use.(6) Another significant association was near *CYP2D6* (rs3021082, p-value=1.50E-13), which encodes an enzyme that is responsible for the metabolism of multiple opioids and many other drugs.(19,20) Furthermore, “Normal” yielded a genome-wide significant association at the rs10460536 (p-value=1.60E-09) near the *TTC7A* gene. No genome-wide significant associations beyond *OPRM1* were identified for “Euphoric,” “Energized,” “Like Overall,” and “Itchy”. Finally, “Less Pain” and “Constipation” did not yield any genome-wide significant associations.

To prioritize putative effector genes, we examined convergence across several gene-based annotation methods, including MAGMA, H-MAGMA, and S-PrediXcan (**Tables S9-S12**). The strongest and most consistent evidence was observed at *OPRM1* for 5 of the 8 subjective effects. *CYP2D6* was implicated for “Nauseated” and “Constipation.” Additional gene-level findings, particularly for “Nauseated”, included *EBF1*, *TCF20*, *CDK5RAP3*, *SEPT3*, and genes within the *HOXB* cluster, although these showed less extensive convergence across traits and methods (**Table S12**).

Drug repositioning analyses identified compounds whose gene targets were associated with subjective effects (**Table S13**). DRUGSETS identified 48 Bonferroni-significant drug-trait associations across seven of the 8 subjective effects, with the largest number observed for “Nauseated” (n=25). Several findings involved opioid receptor modulators, such as alvimopan, methylnaltrexone, nalmefene, eluxadoline, and tianeptine, for six of the eight subjective effects. Other associations involved serotonergic, adrenergic, histaminergic, and dopaminergic compounds, including ondansetron and hydroxyzine for “Nauseated” and paroxetine and fluoxetine for “Normal.”

### Multi-ancestry GWAS

The multi-ancestry GWAS identified 17 genome-wide significant associations at 13 independent genomic loci (**Figure 1B**, **Table S8**). In addition to the loci identified in the European-like cohort, we detected a genome-wide significant association for “Nauseated” near *SLC35B3/HULC* (rs4959482; p-value=4.02E-08) and for “Constipation” near *CYP2D6* (rs56023519; p-value=5.41E-09). At the *OPRM1* locus, the lead variant for “Itchy” changed from rs601509 to rs1799971 (which were not in LD, r^2^=0.06), and the lead variant for “Energized” changed from rs111385418 to rs78830325 (which were in LD, r^2^=0.53).

### Genetic correlation analyses

We examined genetic correlations among each of the subjective effects traits (**Figure 2A**). Positive effects, namely “Like Overall”, “Energized” and “Euphoric” were strongly genetically correlated with one another, (r_g_=0.96-1.00) indicating substantial shared genetic architecture underlying positive initial opioid experiences. “Normal” and “Less Pain” also clustered with these three positive subjective effects, although their correlations were weaker (r_g_=0.57-0.99 for Normal; r_g_= -0.02-0.43 for Less Pain). Negative effects also clustered together, albeit with weaker correlations (r_g_=0.30-0.72). Genetic correlations between negative and positive effects were weaker and more heterogeneous (r_g_=-0.23-0.48).

**Figure 2.**
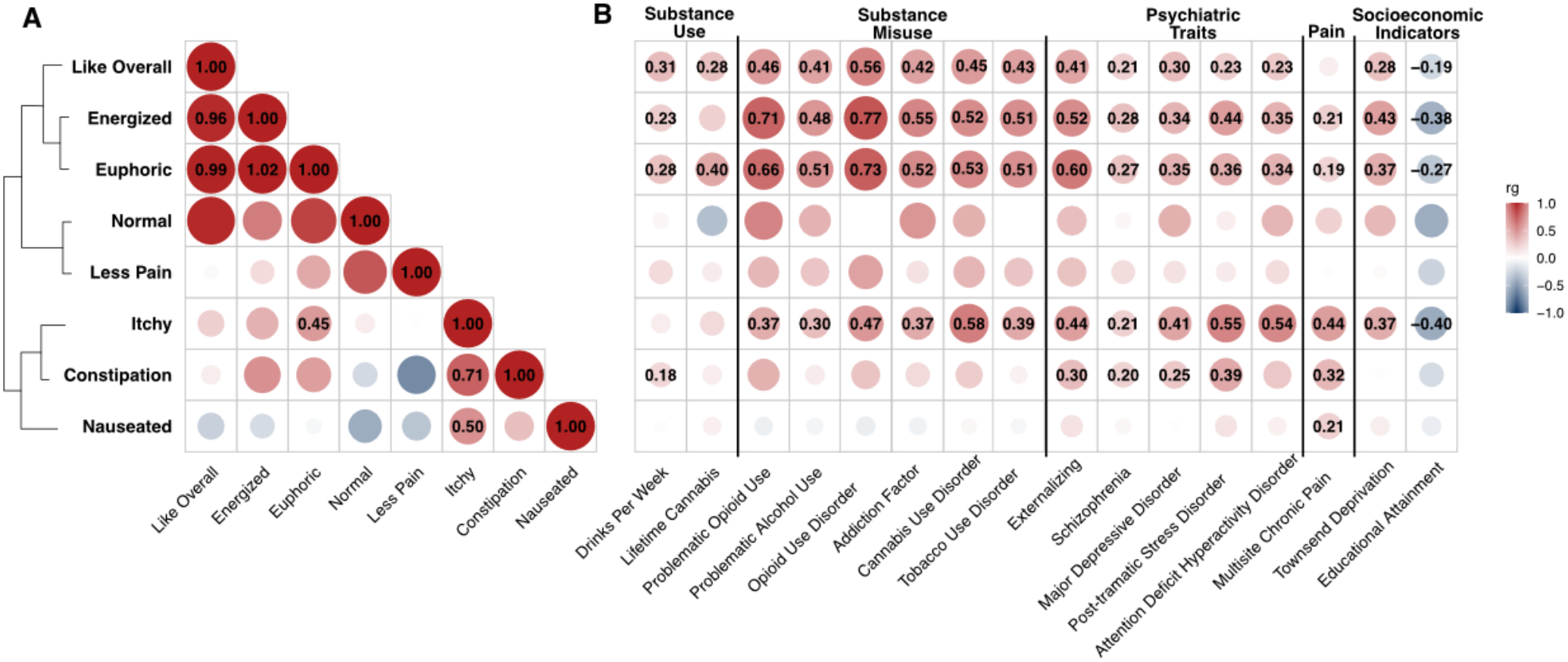
Genetic correlations among initial opioid subjective effects and with external traits. (**A**) Bubble heatmap showing pairwise genetic correlations (**r_g_**) among opioid subjective effects at first use. The dendrogram shows hierarchical clustering of subjective effects based on their genetic correlations. (**B**) Genetic correlations between subjective effects (labeled in panel A) and 16 external phenotypes spanning substance use, substance misuse, psychiatric, pain, and socioeconomic characteristics. In both panels, circle size and color reflect the magnitude and direction of the correlation (red = positive, blue = negative), and numbers indicate r_g_ estimates. Only Bonferroni significant genetic correlations are shown as numbers within the circles, using thresholds of p-value<1.79E-03 for correlations among the eight subjective effects in panel A and p-value<3.13E-03 with the 16 external phenotypes in panel b; see **Table S14** for complete external-trait genetic correlation results.

We then examined genetic correlations between subjective effects and 16 traits spanning substance use, substance misuse, psychiatric conditions, pain, and socioeconomic characteristics (**Figure 2B**; **Table S14**). “Like Overall”, “Energized”, and “Euphoric” showed broadly consistent positive genetic correlations with measures of substance use (drinks per week and lifetime cannabis). Genetic correlations with substance use disorders (**SUDs**; OUD, cannabis use disorder, and tobacco use disorder) and related phenotypes (addiction factor, problematic opioid use and problematic alcohol use) were stronger than substance use, with the strongest being OUD [“Energized” (r_g_=0.77, p-value=7.26E-09), “Euphoric” (r_g_=0.73, p-value=1.78E-10), and “Like Overall” (r_g_=0.56, p-value=5.55E-08)]. Only one negative subjective effect (“Itchy”) was significantly positively genetically correlated with SUDs, including OUD (r_g_=0.47, p-value=3.93E-07).

The positive subjective effects “Like Overall”, “Energized”, and “Euphoric” and the negative effects “Itchy” and “Constipated” were positively genetically correlated with several psychiatric traits: externalizing (r_g_=0.30 to 0.52; p-value=1.23E-18 to 3.63E-05); schizophrenia (r_g_=0.20 to 0.28; p-value=2.87E-07 to 1.00E-03); major depressive disorder (r_g_=0.25 to 0.41; p-value=4.83E-15 to 3.00E-04); post-traumatic stress disorder (r_g_=0.23 to 0.55; p-value=9.89E-22 to 1.82E-05); and attention-deficit/hyperactivity disorder (r_g_=0.24 to 0.54; p-value=2.77E-18 to 5.80E-03).

The pattern of genetic correlations with multisite chronic pain was positive but differed in magnitude: “Itchy” showed the strongest genetic correlation (r_g_=0.44, p-value=5.88E-14), followed by “Constipated” (r_g_=0.32, p-value=2.00E-04), “Nauseated” (r_g_=0.21, p-value=1.22E-05), “Energized” (r_g_=0.21, p-value=9.00E-04), and “Euphoric” (r_g_=0.19, p-value=1.10E-03).

Notably, “Like Overall” was not significantly genetically correlated with multisite chronic pain (r_g_=0.08, p-value=0.174), suggesting that genetic overlap with pain may vary across positive subjective effects of opioids.

Similar to the pattern observed for SUDs, the positive subjective effects “Like Overall”, “Energized”, and “Euphoric” and the negative effect “Itchy” showed significant positive genetic correlations with the Townsend Deprivation Index (r_g_=0.28 to 0.43; p-value=1.37E-08 to 2.00E-04) and negative genetic correlations with educational attainment (r_g_= -0.19 to -0.40; p-value= 4.38E-17 to 1.22E-05).

### Local genetic correlations

Local genetic correlations can identify relationships at specific loci that may be obscured in genome-wide genetic correlation analyses. To characterize where and in which direction subjective effects and OUD share genetic effects, we estimated local genetic correlations using LAVA (**Table S15**). At the *OPRM1* locus, positive local genetic correlations with OUD were observed for “Energized” (ρ=0.90, p-value=4.33E-05), “Euphoric” (ρ=0.86, p-value=1.50E-05), “Like Overall” (ρ=0.82, p-value=1.69E-05), “Nauseated” (ρ=0.65, p-value=4.50E-04), and “Itchy” (ρ=0.50, p-value=2.06E-03). Whereas at the *EBF1* on chromosome 5, “Nauseated” showed negative local genetic correlations with OUD (ρ=-0.54, p-value=2.36E-03). Similarly, “Nauseated” also showed negative local genetic correlations at the *TLX1* locus on chromosome 10 (ρ=-0.52, p-value=5.40E-03).

### Polygenic score analysis

We next performed polygenic prediction for each of the subjective effects and OUD in All of Us to understand whether the subjective effects PGSs could be useful for predicting OUD. In the European-like group, all but “Less Pain” and “Nauseated” were positively associated with OUD (7,175 OUD cases and 273,511 controls; **Figure 3A**, **Table S16**). The strongest associations were observed for “Like Overall” (OR=1.114, 95% CI: 1.088-1.141), “Euphoric” (OR=1.112, 95% CI: 1.086-1.138), “Itchy” (OR=1.150, 95% CI: 1.123-1.178), and “Energized” (OR=1.142, 95% CI: 1.115-1.169), followed by “Constipation” (OR=1.053, 95% CI: 1.029-1.079) and “Normal” (OR=1.053, 95% CI: 1.028-1.078). Adjusting for a PGS calculated from a prior OUD GWAS(3) did not substantially alter these associations (**Table S16**). Models combining the OUD PGS generally increased pseudo-R^2^ values beyond the OUD PGS alone (**Figure 3B**). We observed generally similar but weaker patterns in the Latin-like (2,252 OUD cases and 94,535 controls) and African-like (3,227 OUD cases and 87,191 controls) groups (**Table S16**).

**Figure 3.**
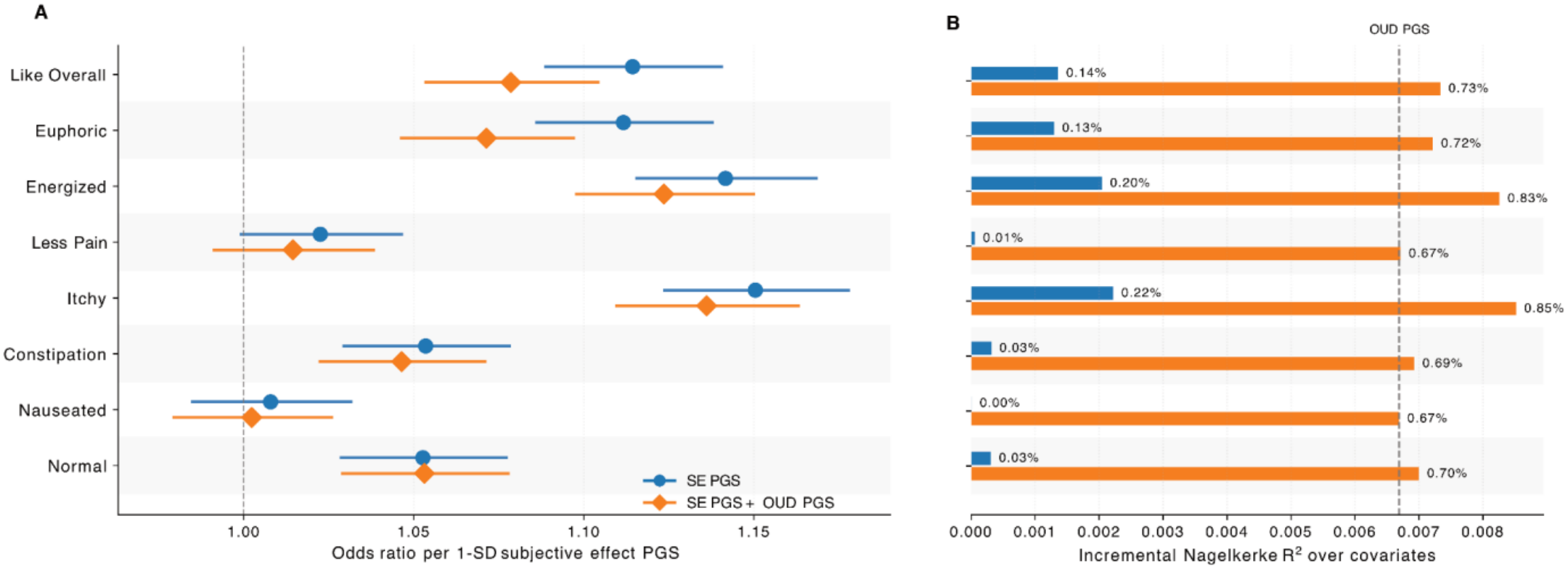
Associations with OUD for opioid subjective effect polygenic scores in an All of Us Cohort. (**A**) Odds ratios for OUD per 1-SD increase in each subjective effect PGS, estimated before and after adjustment for the OUD PGS. Points represent odds ratios and horizontal lines represent 95% confidence intervals; the vertical dashed line indicates the odds ratio of 1. (**B**) Incremental Nagelkerke pseudo-R^2^ relative to the covariate-only model for models containing each subjective effect PGS alone or together with the OUD PGS. The vertical dashed line indicates the variance explained by the OUD PGS alone (0.67% variance explained).

We next evaluated associations between each of the eight subjective effect PGSs and 2,122 medical phenotypes in the European cohort (**Figure 4**; **Tables S17-S18**). Nicotine dependence showed the broadest overlap, with significant positive associations across six PGSs (“Like Overall,” “Euphoric,” “Energized,”, “Normal”, “Itchy,” and “Less Pain”; OR_range_=1.04-1.09). Substance use disorders, mood and anxiety disorders, and hepatitis C were also positively associated with multiple PGSs (“Like Overall,” “Euphoric,” “Energized”, and “Itchy”; OR_range_=1.04-1.19.). The overlap also extended to pain-related phenotypes: chronic pain syndrome was associated with all four of these PGSs, while back pain and abdominal pain were associated with “Euphoric,” “Energized,” and “Itchy”. Additional associations were observed between these four PGSs and respiratory and metabolic conditions, including COPD. Overall, associations were concentrated among the “Like Overall,” Euphoric”, “Energized,” and “Itchy” PGS, with fewer associations observed for the other subjective effect PGSs.

**Figure 4.**
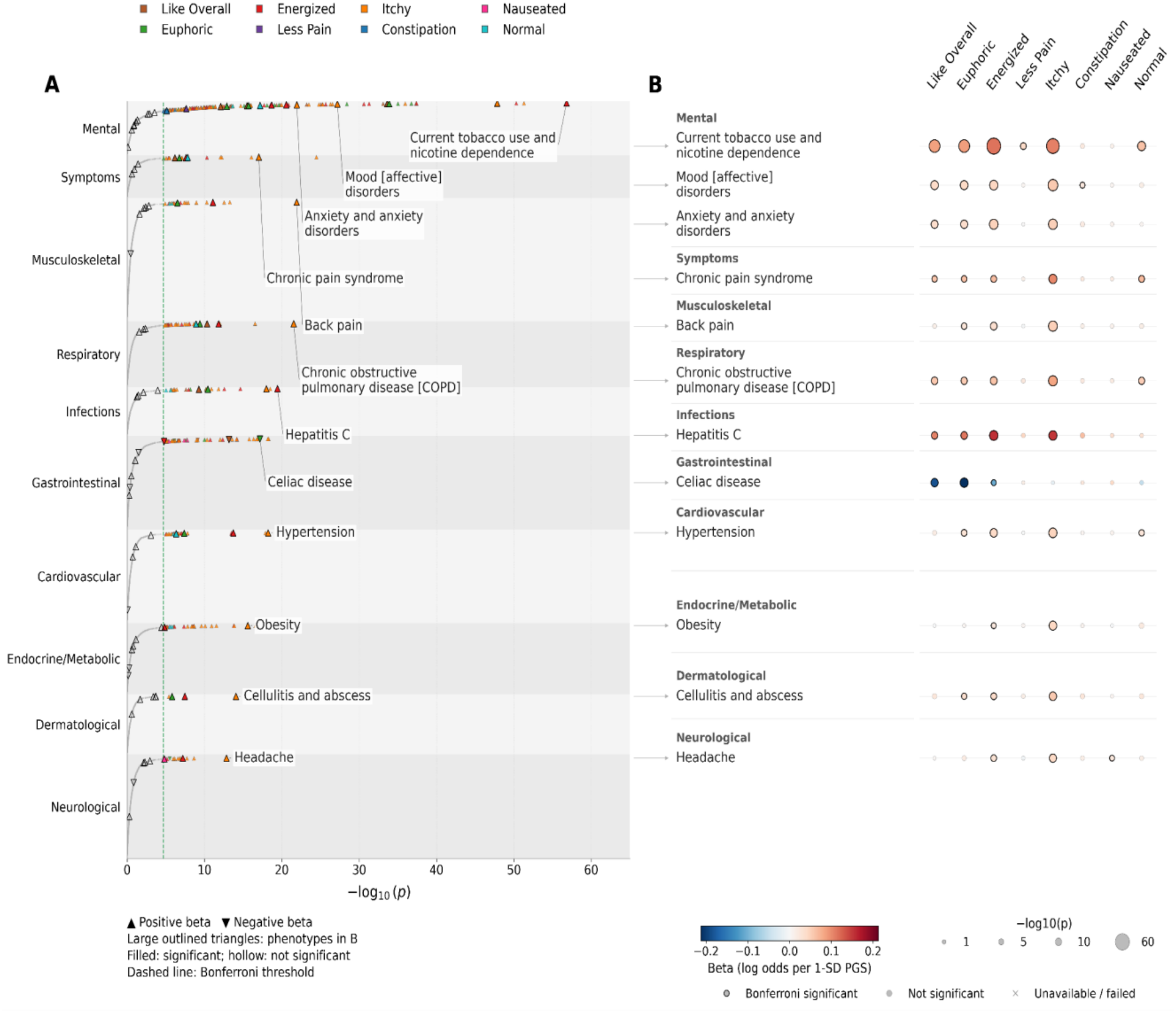
Phenome-wide associations and associations with OUD for opioid subjective effect polygenic scores in an All of Us Cohort. (**A**) Phenome-wide association scan of eight opioid subjective effect polygenic scores (PGSs) across 2,122 Phecode X phenotypes. Each triangle represents a phenotype-PGS association and is colored by subjective effect; upward- and downward-pointing triangles indicate positive and negative associations, respectively. The horizontal dashed line indicates the Bonferroni-corrected significance threshold of p = 2.36E-05, and selected associations are labeled. (**B**) Dot plot of selected Phecode X phenotypes.

### Multi-trait analysis of GWAS (MTAG)

Because “Like Overall,” “Euphoric,” “Energized,” and “Itchy” showed significant positive genetic correlations with OUD, we conducted multi-trait GWAS pairing each subjective effect with OUD to increase statistical power (**Figure S1**; **Table S19**). In the original GWAS, genome-wide significant associations for these four effects were limited to the *OPRM1* region. MTAG strengthened the associations at *OPRM1* (rs1977791, p-value=2.73E-22-3.31E-16) and identified six additional associations across four regions. These included associations at *TLX1* for “Like Overall” (rs60955665, p-value=6.65E-10) and “Energized,” (rs11591367, p-value=2.07E-09); at *FURIN* for “Euphoric” (rs4702, p-value=3.89E-11) and “Energized,” (rs4702, p-value=8.28E-10); and at chr6p22.2 and chr11p13 for “Euphoric” (rs6929812, p-value=3.54E-08; rs1481294, p-value=4.25E-08, respectively). Gene- and transcriptome-based analyses of the MTAG results continued to support *OPRM1* and provided additional convergent support for *FURIN* (**Tables S20-S24**).

## METHODS

### Study design, cohort acquisition and phenotype description

Participants included 169,268 research-consented individuals from 23andMe Research Institute, a nonprofit medical research organization. This or some research was initiated/conducted while 23andMe, Inc. operated as a for-profit entity. Participants provided study specific informed consent and volunteered to participate in the research online, under a protocol approved by the external AAHRPP-accredited Salus IRB (https://www.versiticlinicaltrials.org/salusirb). The data included in this study was collected from May 23, 2023 to May 15, 2025 (recruitment is still ongoing). Recruitment targeted US-based 23andMe participants who had previously reported taking an opioid prescription pain medication. Participants were invited via email and could access the survey through the 23andMe website and app. No compensation was provided.

Only participants who endorsed the statement, “Have you ever taken any opioid pain medications or narcotics regardless of whether they were prescribed to you or not? For example, codeine, hydrocodone, oxycodone, or morphine”, were included in the study. These participants were asked 8 questions about their initial subjective effects to opioids (“When you first took pain medication, to what extent did you feel…”), including 4 questions about positive effects (i.e. “Euphoric”, “Energized”, “Normal”, and “Like the way you feel overall” [“Like Overall”]), 3 questions about negative effects (i.e., “Nauseated”, “Constipation”, and “Itchy”), and1 question about analgesia (e.g. “When you first took pain medication, to what extent did you feel less pain?”). Response options included: “Not at all”, “Mildly”, “Moderately”, “Very much”, “Extremely”. These questions were adapted from the Opioid Checklist (16), the Addiction Research Center Inventory (17), and the History of Opioid Medical Exposure (18). These participants were also asked 1 question about self-reported diagnosis of OUD (**Table S1**).

Participants were excluded if they failed an attention-check item, reported an age at first opioid use greater than their age at the time of the survey, were younger than 18 or older than 90 years, or reported first opioid use at 12 years of age or younger.

### Genome-wide association analyses

Saliva samples were processed for DNA extraction and genotyping at Laboratory Corporation of America facilities operating under Clinical Laboratory Improvement Amendments certification and College of American Pathologists accreditation. Genotyping was performed using one of five genotyping platforms. Genotype quality control, phasing, imputation, ancestry assignment, and the removal of close relatives were performed by 23andMe using established procedures described in the **Supplemental Methods**.

Genome-wide association analyses were conducted separately for eight subjective effects: “Like Overall,” “Euphoric,” “Energized,” “Normal,” “Less Pain,” “Nauseated,” “Constipation,” and “Itchy.” Responses were analyzed as quantitative ordinal phenotypes coded from 0 (“Not at all”) to 4 (“Extremely”). Analyses were restricted to unrelated participants. Within each genetic ancestry group, associations between imputed allele dosage and each subjective effect were tested using linear regression under an additive genetic model. Models included age, sex, genotyping-platform indicators, and ancestry-specific genetic principal components (5 in the European-like analyses, 9 in the Latin-like analyses, and 6 in the African-like analyses).

Variants with minor allele frequencies below 1% in the European-like analyses or below 5% in the Latin-like and African-like analyses were excluded. Summary statistics were quality controlled separately for each subjective effect GWAS and genetic ancestry group using EasyQC (21). Variants were removed if they had missing or invalid p-values, effect estimates, standard errors, allele frequencies, or imputation-quality values. Variants with standard errors less than or equal to zero were also excluded. Analyses were restricted to biallelic single-nucleotide variants, with strand-ambiguous variants and duplicate variant identifiers removed. The numbers of variants retained following quality control are reported in **Table S3**.

### Multi-ancestry meta-analysis

For each subjective effect, ancestry-stratified GWAS summary statistics were combined using a fixed-effect inverse-variance weighted meta-analysis implemented in METAL (22).

Variants were matched by SNP identifiers and harmonized across genetic ancestry groups using the effect and non-effect alleles. Between-group heterogeneity was evaluated using Cochran’s Q test and quantified using the *I^2^* statistic. Unless otherwise specified, subsequent analyses were conducted using the European-like GWAS summary statistics.

### Heritability

SNP-based heritability (**SNP-h^2^**) was estimated separately for each subjective effect and genetic ancestry group using LD Score regression [**LDSC** (23)]. GWAS summary statistics were first processed using the *munge_sumstats.py* function to harmonize alleles and restrict analyses to well-imputed HapMap3 single-nucleotide variants represented in the corresponding linkage disequilibrium reference panel. Ancestry-matched precomputed LD scores derived from the 1000 Genomes Project were used, with European, African, and Admixed American reference panels applied to the European-like, African-like, and Latin-like GWAS, respectively.

### Gene- and transcriptome-based analyses

We conducted bioannotation and bioinformatic analyses to further characterize the loci identified by the GWAS. Gene-based associations were tested using Multi-marker Analysis of GenoMic Annotation [**MAGMA** v1.10 (24)]. Statistical significance was defined using a Bonferroni-corrected threshold accounting for the total number of genes tested (18,450) per trait (p-value < 2.71E-06; **Table S9**).

We also performed Hi-C-informed MAGMA [**H-MAGMA** (25)], which assigns noncoding variants to genes using chromatin-interaction profiles. Six reference datasets were examined: adult brain, fetal brain, cortical neurons, midbrain dopaminergic neurons, induced pluripotent stem cell-derived neurons, and induced pluripotent stem cell-derived astrocytes. Statistical significance was defined using a Bonferroni-corrected threshold of p-value < 9.36E-07 (**Table S10**).

Transcriptome-wide association analyses were conducted using S-PrediXcan(26) to test associations between genetically predicted gene expression and each subjective effect across 13 brain tissues. Bonferroni correction was applied separately according to the number of genes tested within each tissue, resulting in significance thresholds ranging from p-value < 7.41E-06 to p-value < 1.97E-05 (**Table S11**).

Overlap among significant locus-level, MAGMA, H-MAGMA, and S-PrediXcan findings was examined to identify genes supported by multiple analytical approaches (**Table S12**).

### Drug-repositioning

Drug-repositioning analyses were performed using DRUGSETS (27) to test whether genes targeted by or interacting with individual drugs were enriched for associations with each subjective effect. Competitive gene-set analyses were conducted using MAGMA while conditioning on the complete set of genes represented across the drug-related gene sets.

Statistical significance was defined using a Bonferroni-corrected threshold of p-value < 4.17E-05 (**Table S13**).

### Genetic correlation analyses

Genetic correlations (**r_g_**) were estimated using LDSC (28) and were restricted to the European-like GWAS because of the lack of available well-powered GWAS in other ancestries. To aid interpretation of their correlation structure, hierarchical clustering was applied to the resulting matrix using Ward’s minimum variance method. Significance for correlations among the subjective effects was defined using a Bonferroni-corrected threshold of p-value < 1.79E-03.

We then estimated genetic correlations between each subjective effect and 16 previously published phenotypes spanning substance use, substance misuse and dependence, psychiatric traits, pain, and socioeconomic characteristics. Genetic correlation estimates with the external traits are reported in **Table S14**. Significance for the external-trait analyses was defined using a Bonferroni-corrected threshold of (p-value < 3.13E-03).

### Local genetic correlations

Local genetic correlation between each subjective effect and OUD were estimated using LAVA v0.1.5 (29). Analyses used the European-like subjective effect GWAS summary statistics and summary statistics from the largest published European-ancestry OUD GWAS (3). The genome was partitioned into 2,495 approximately LD-independent loci, and local LD was estimated using a European reference panel.

For each subjective effect-OUD pair, univariate local genetic analyses were first conducted across all loci. Bivariate analyses were restricted to loci showing evidence of local genetic association with both the subjective effect and OUD at p-value < 1.0E-04. Within these loci we estimated the local genetic correlation (ρ) and its corresponding p-value. Bonferroni correction was applied separately for each subjective effect according to the number of loci entering the bivariate analysis, resulting in significance thresholds ranging from p-value < 8.33E-03 to p-value < 1.67E-02 (**Table S15**). Because the subjective effect and OUD GWAS samples did not overlap, sampling covariance attributable to participant overlap was assumed to be zero.

### Phenome-wide association study

Phenome-wide association analyses were conducted in 207,473 unrelated All of Us participants assigned to the European-like genetic ancestry group with complete model covariates using electronic health record-derived Phecode X phenotypes from the Controlled Tier CDR v9. Phenotype construction and association testing were based on the PheTK package v0.3.6 (30). The statistical association tests were performed separately for each PGS.

Each PGS was standardized to a mean of 0 and a standard deviation of 1 within the analysis sample. The analysis was restricted to 2,122 Phecode X phenotypes with at least 50 cases. Case status required at least two qualifying code occurrences. For each subjective effect PGS, associations with the 2,122 phenotypes were tested using logistic regression adjusted for sex at birth, age at the last electronic health record event, electronic health record observation length, and the first 10 genetic ancestry principal components. Statistical significance was defined separately for each PGS using a Bonferroni-corrected threshold of 2.36E-05 (0.05/2,122) (**Tables S17-S18**).

### Polygenic score analyses

For the primary European-like cohort analysis, PGS were calculated for the eight opioid subjective effects using effect estimates from the corresponding European-like GWAS. An additional PGS was calculated using summary statistics from a previously published OUD GWAS (3). Posterior variant effect sizes were estimated using PRS-CS (31), and individual-level scores were calculated in PLINK(32). Each PGS was standardized to a mean of 0 and a standard deviation of 1 within the analysis sample.

Associations between the subjective effect PGSs and OUD were tested in 280,686 unrelated All of Us participants assigned to the European-like genetic ancestry group, including 7,175 OUD cases and 273,511 controls. OUD was defined from electronic health record data using the inclusive set of qualifying diagnostic codes described in the Supplemental Methods. Associations were estimated using logistic regression implemented in the *statsmodels* package in Python. All models included age, sex at birth, and the first 10 genetic principal components.

For each subjective effect, we first fitted a model containing the corresponding subjective effect PGS and the covariates. We then fitted a combined model that additionally included the OUD PGS to determine whether the subjective effect PGS was associated with OUD after accounting for established OUD polygenic liability. Odds ratios and 95% confidence intervals represent the change in the odds of OUD per 1-SD increase in the subjective effect PGS. Model performance was evaluated using the incremental Nagelkerke pseudo-R^2^, calculated relative to the covariate-only model. The incremental pseudo-R^2^ of the OUD-PGS-only model was also calculated to provide a reference for evaluating the combined models (**Figure 3B**; **Table S16**).

Additional analyses evaluated subjective effect PGSs derived using PRS-CSx (33), incorporating GWAS summary statistics from European-like, African-like, and Latin-like participants. African-like and Latin-like ancestry-specific scores were evaluated in All of Us participants assigned to the African-like and Admixed American-like genetic ancestry groups, respectively. Scores constructed using the PRS-CSx meta-analyzed posterior effect estimates were evaluated separately in African-like, and Admixed American-like participants. Associations with OUD were tested within each ancestry group using logistic regression adjusted for age, sex at birth, and the first 10 genetic ancestry principal components, with related participants excluded. Due to limitations in the availability of ancestry-specific OUD GWAS summary statistics, these analyses evaluated subjective effect PGSs without adjustment for an OUD PGS (**Table S16**).

### Multi-trait analysis of GWAS

Multi-trait analysis of GWAS [**MTAG** (34)] was used to leverage genetic overlap between initial opioid subjective effects and OUD. Analyses were restricted to the four subjective effects that showed significant genome-wide genetic correlations with OUD: “Like Overall,” “Euphoric,” “Energized,” and “Itchy.” Each subjective effect was analyzed separately with OUD. Analyses used the European-like subjective effect GWAS summary statistics and summary statistics from the published European-like ancestry OUD GWAS.

Before analysis, summary statistics were harmonized to retain variants with compatible alleles and valid effect estimates and standard errors in both contributing GWAS. For each subjective effect-OUD pair, MTAG generated trait-specific association estimates that incorporated information from the genetic covariance between the two phenotypes. Genome-wide significance was defined as p-value < 5.0E-08 (**Table S19**).

The subjective effect-specific MTAG summary statistics were subsequently evaluated using the MAGMA, H-MAGMA, and S-PrediXcan procedures described above. The same gene-level significance criteria used for the original European-like GWAS were applied to the MTAG results. Overlap among genome-wide significant loci and significant gene- and transcriptome-based findings was examined to identify genes supported by multiple analytical approaches (**Tables S20-S23**).

## DISCUSSION

Initial subjective effects of prescription opioids, including analgesic, positive and negative responses, are strong predictors of subsequent consumption and development of OUD(7,8).

Based on twin studies, we hypothesized that individual differences in these subjective effects would be influenced by genetic differences.(14) To test this hypothesis, we performed GWAS of eight initial subjective drug effects in 169,268 people. We confirmed that subjective effects are heritable. Our multi-ancestry GWAS identified 17 genome-wide significant associations across 12 loci. Genetic correlations and PGS for positive subjective effects “Like Overall,” “Euphoric,” “Energized,” and a negative effect “Itchy”, were positively associated with OUD, and a broad range of comorbid clinical outcomes, such as other substance use disorders, anxiety, and pain. Combining PGS for subjective effects with external OUD PGS explained more variance in OUD diagnosis based on ICD codes than OUD PGS alone, suggesting that studying early subjective effects can recapitulate important stages of OUD vulnerability that are otherwise often understudied and currently not used clinically. These results demonstrate that genetic studies of these initial subjective effects, which can be performed at scale, provide an efficient strategy for identifying loci contributing to OUD vulnerability. Furthermore, identifying the subset of OUD associated loci that act via subjective effects provides additional mechanistic insight into the pathophysiology of developing OUD.

In the multi-ancestry GWAS, 5 of the 8 subjective effects showed associations at the *OPRM1* locus, which encodes the μ-opioid receptor, the primary molecular target of prescription opioids. Three of those five traits (“Euphoric,” “Itchy,” and “Nauseated”) implicated the functional coding variant rs1799971 (A118G; Asn40Asp), which was originally identified by Bond et al (1998)(35) and has since been repeatedly implicated by GWAS of OUD and related traits(3–5). The rs1799971-G allele, which has been associated with lower risk for OUD, was associated with lower overall sensitivity including both positive (“Euphoric”) and negative (“Itchy” and “Nauseated”) effects. Opioid-induced pruritus is closely linked to μ-opioid receptor activation, and the association of “Itchy” with the *OPRM1* locus suggests that it may capture direct pharmacological sensitivity to opioids (36,37). In addition, two positive subjective traits (“Like Overall” and “Energized”) were associated with two other SNPs that were not in LD with rs1799971, indicating that there are at least two distinct genetic signals near *OPRM1* that influence subjective effects of opioids and OUD. The possibility that there may be two independent loci near *OPRM1* was previously suggested by Gaddis et al. (4), while our data lend some support to this hypothesis, additional fine-mapping, potentially in larger, better powered datasets, will be needed to resolve this issue. In addition to the GWAS results, gene- and transcriptome-based analyses provided additional support for *OPRM1* across several subjective effects. Local genetic correlations at this locus were also positive between OUD and “Like Overall,” “Euphoric,” “Energized,” “Itchy,” and “Nauseated.” Together, these findings suggest that genetic variation at *OPRM1* modulates the strength of opioids to induce both positive and negative subjective effects; the net effect of these differences is associated with greater risk of OUD.

The multi-ancestry GWAS also identified significant associations with variants near *CYP2D6* and two negative subjective effects, “Nauseated” and “Constipated.” *CYP2D6* metabolism of several opioids produces more potent metabolites (e.g. hydrocodone to hydromorphone). There are more than 100 *CYP2D6* alleles that modulate CYP2D6 activity(19); given of the allelic heterogeneity and the variety of drugs consumed by participants, the exact drivers of this signal are difficult to resolve, but the finding emphasizes the importance of pharmacokinetic factors, similar to alcohol [*ALDH2*, *ADH1B*; (38)], and caffeine [*CYP1A2*; (39,40)].

Beyond *OPRM1* and *CYP2D6*, the remaining associations in the multi-ancestry GWAS were with rs10460536 near the *TTC7A* gene and “Normal”, and 11 loci associated with “Nauseated”. In fact, “Nauseated” exhibited the most distinct genetic architecture. It had the highest SNP-based heritability estimate and several of the associations converged with GWAS of non-drug induced motion sickness (41), such as variants within or near the *SLC35B3*, *AUTS2*, *PDZRN4*, and *DOK5/CBLN4*. Intriguingly, while the genetic correlations between “Nauseated” and OUD were not significant, “Nauseated” was significantly associated with a locus near *LRRIQ3*, which replicated a signal from our prior GWAS of problematic opioid use (6).

The genetic correlation analyses consistently showed that “Like Overall,” “Euphoric,” and “Energized” were positively genetically correlated with OUD and with several other measures of substance use and SUDs. These correlations were generally stronger and more consistent for problematic use phenotypes than for consumption phenotypes. The PGS analyses further identified that six of the eight subjective effects were positively associated with OUD, even after controlling for the OUD PGS. Furthermore, models combining the OUD PGS with the PGS for “Like Overall,” “Euphoric,” “Energized,” or “Itchy” explained more variance than the model containing the OUD PGS alone. This convergence supports theories emphasizing heightened sensitivity to the rewarding effects of drugs as a component of addiction vulnerability and reinforces the phenotypic associations observed in our companion study (8). The particularly strong genetic correlation between “Energized” and OUD is also broadly consistent with theories emphasizing psychomotor activation and incentive sensitization in addiction (42,43), although the subjective experience of feeling energized cannot be assumed to directly measure these mechanisms. “Itchy” was the only negative subjective effect significantly genetically correlated with OUD. This finding is consistent with a prior study showing that individuals with OUD report greater opioid-induced pruritus than individuals who misuse opioids without developing OUD (7,44). Although the mechanisms underlying this association remain unclear, these findings suggest that genetic liability to OUD may involve heightened sensitivity to opioids. Because of these strong genetic correlations between “Like Overall,” “Euphoric,” “Energized,” and “Itchy” with OUD, we conducted exploratory MTAG analyses, which identified additional associations beyond *OPRM1*, such as *FURIN* for “Euphoric” and “Energized”, which has been associated with prior OUD GWAS (3,5), as well as additional associations that require confirmation in larger cohorts.

“Nauseated” showed little evidence of genome-wide genetic overlap with OUD or the other external phenotypes examined, apart from multisite chronic pain. Although its local genetic correlation with OUD was positive at *OPRM1*, negative local genetic correlations were observed at the *EBF1* and *TLX1* loci. This regional heterogeneity suggests that nausea reflects multiple biological processes whose relationships with OUD may differ: μ-opioid receptor-mediated sensitivity at *OPRM1* may share liability with OUD, whereas genetic influences at other nausea-related loci may operate differently. The negative local correlations are consistent with the possibility that some negative opioid responses are related to lower OUD liability, as proposed in models emphasizing reduced sensitivity to adverse drug effects as a risk factor for problematic use. However, the absence of a significant genome-wide correlation and the noncausal nature of local genetic correlations preclude interpreting nausea itself as protective.

This work is not without limitations. First, subjective effects were assessed retrospectively and may be affected by biased or inaccurate recall, particularly when considerable time had elapsed since initial opioid exposure. Second, information about the specific opioid, dose, route of administration, indication, and context of initial use was unavailable, and these factors may contribute to heterogeneity in subjective responses. Third, 23andMe research participants are not representative of the general population, which may limit the generalizability of the findings. The substantially smaller African-like and Latin-like samples provided limited power to estimate SNP-based heritability or identify ancestry-specific associations. Fourth, the modest SNP-based heritability estimates and PGS effect sizes indicate that common genetic variation explains only a limited proportion of individual differences in initial opioid responses. Larger, more diverse, prospectively assessed cohorts with detailed information about opioid exposure will be necessary to replicate these findings and clarify the mechanisms connecting initial opioid responses with OUD liability.

In summary, initial subjective effects of prescription opioids are heritable and genetically correlated with OUD, further indicating that these early responses capture components of the liability to develop OUD not fully represented by current OUD GWAS. Together, these findings establish initial opioid subjective effects as genetically informative phenotypes and provide a foundation for investigating the biological pathways connecting early opioid response with vulnerability to development of OUD.

## Data Availability

All data produced in the present study are available upon reasonable request to the authors and agreement with 23andMe Research Institute.

## ACKNOWLEDGEMENTS

This work was supported by National Institutes of Health grant numbers DP1DA054394 (JJM, SSR), R01DA061977 (AAP, SSR, JG), P50DA037844 (AAP, SSR), T32GM139790 (JG),

1F31DA067203 (JG). L40AA031140, T33KT6694 (NCK). JM is supported by the Peter Boris Chair in Addictions Research and a Canada Research Chair in Translational Addiction Research (CRC-2020-00170).

We would like to thank the research participants and employees of 23andMe for making this work possible.

The following members of the 23andMe Research Team contributed to this study: Noura S. Abul-Husn, Aditya Ambati, Stella Aslibekyan, James R. Ashenhurst, Adam Auton, Robert K. Bell, Rebecca M. K. Berns, Kahsaia de Brito, Stacey B. Detweiler, Emily DelloRusso, Sayantan Das, William A. Freyman, Chris German, Anna Guan, Éadaoin Harney, Alejandro Hernandez-Chavez, Barry Hicks, David A. Hinds, Ethan M. Jewett, Bertram L. Koelsch, Matthew J. Kmiecik, Alan Kwong, Katelyn Kukar Bond, Alisa P. Lehman, Keng-Han Lin, Matthew H. McIntyre, Steven J. Micheletti, Alexander Moran, G. David Poznik, Emily M. Rios, Shubham Saini, Anjali J. Shastri, Qiaojuan Jane Su, Ruth I. Tennen, Vinh Tran, Joyce Y. Tung, Catherine H. Weldon, Peter R. Wilton, R. Ryanne Wu, Jingran Wen, Wanwan Xu.

We gratefully acknowledge *All of Us* participants for their contributions, without whom this research would not have been possible. We also thank the National Institutes of Health’s *All of Us* Research Program for making available the participant data examined in this study. The *All of Us* Research Program is supported by the National Institutes of Health, Office of the Director: Regional Medical Centers: 1 OT2 OD026549; 1 OT2 OD026554; 1 OT2 OD026557; 1 OT2 OD026556; 1 OT2 OD026550; 1 OT2 OD 026552; 1 OT2 OD026553; 1 OT2 OD026548; 1 OT2 OD026551; 1 OT2 OD026555; IAA #: AOD 16037; Federally Qualified Health Centers: HHSN 263201600085U; Data and Research Center: 5 U2C OD023196; Biobank: 1 U24 OD023121; The Participant Center: U24 OD023176; Participant Technology Systems Center: 1 U24 OD023163; Communications and Engagement: 3 OT2 OD023205; 3 OT2 OD023206; and Community Partners: 1 OT2 OD025277; 3 OT2 OD025315; 1 OT2 OD025337; 1 OT2 OD025276.

