## Supplemental Materials for "The genetic architecture of initial subjective effects of opioids and their relationship with opioid use disorder"

**SUPPLEMENTAL METHODS**

**Survey Administration and Phenotypes**

Participants included 169,268 research-consented individuals from 23andMe Research Institute, a nonprofit medical research organization. The data included in this study was collected from May 23, 2023 to May 15, 2025 (recruitment is still ongoing). This or some research was initiated/conducted while 23andMe, Inc. operated as a for-profit entity. Recruitment targeted US-based 23andMe participants who had previously reported taking a prescription pain medication. Participants were invited via email and could access the survey through the 23andMe website and app. Participation was voluntary, and no compensation was provided. Follow survey specific consent, participants were eligible to complete the survey if they responded affirmatively to the screening question, “*Have you ever taken any opioid pain medications or narcotics, regardless of whether they were prescribed to you or not? For example, codeine, hydrocodone, oxycodone, or morphine?*”.

Genome-wide association analyses (**GWAS**) were conducted for eight subjective effects: “Like Overall,” “Euphoric,” “Energized,” “Normal,” “Less Pain,” “Nauseated,” “Constipation,” and “Itchy.” Each subjective effect was analyzed separately as a quantitative ordinal phenotype. Participants were required to have a valid response only for the phenotype being analyzed; complete responses across all subjective effects were not required. Consequently, the analytic sample varied across subjective effects (**Table S2**).

**Participant-Level Quality Control**

Participants were excluded if they failed the survey attention-check item, reported an age at first opioid use greater than their age at survey completion, were younger than 18 or older than 90 years at survey completion, or reported first opioid use at 12 years of age or younger. These exclusions were applied before phenotype-specific inclusion. Following participant-level quality control, participants with a valid response for a given subjective effect were included in the corresponding GWAS. Final sample sizes for each subjective effect and genetic ancestry group are reported in **Table S2**.

**Local Ancestry**

We performed all GWASs on research-consented participants with the 23andMe Research Institute. Ancestry falls along a spectrum^1,2^. Participants were classified as being of European-like, Latin-like, and African-like genetic ancestry. Individuals were clustered by genetic similarity to a reference panel using local ancestry analysis^3^. The 23andMe algorithm first partitions phased genomic data into short windows of about 300 SNPs. Within each window, a support vector machine classifies individual haplotypes into one of 31 reference populations (<https://www.23andme.com/ancestry-composition-guide/>). The support vector machine classifications are fed into a hidden Markov model that accounts for switch errors and incorrect assignments, and gives probabilities for each reference population in each window. The reference population data is derived from public datasets (the Human Genome Diversity Project, HapMap, and 1000 Genomes), as well as 23andMe research-consented participants who have reported having four grandparents from the same country^3^.

Ancestries are defined as follows:

| **Ancestry** | **Classification Criteria** |
| --- | --- |
| European | European + Middle Eastern > 0.97, European > 0.90 |
| African American + Latin American | European + African + East Asian + Native American + Middle Eastern > 0.90, African + Native American > 0.01 |

**Genotyping, imputation and genome-wide association analyses**

DNA extraction and genotyping were performed from saliva samples by clinical laboratories CLIA-certified and CAP-accredited by the Laboratory Corporation of America. The 23andMe Research Institute conducted quality control, imputation, and univariate genome-wide analyses as previously described^4,5^. Participants were genotyped on one of five Illumina genotyping platforms, containing between 550,000 to 950,000 variants, with 1,522,458 genotyped variants entering the variant-level QC summaries. Samples were genotyped on one of five genotyping platforms. The V1 and V2 platforms were variants of the Illumina HumanHap550 + BeadChip, including about 25,000 custom SNPs selected by 23andMe, with a total of ~560,000 SNPs. The V3 platform was based on the Illumina OmniExpress + BeadChip, with custom content to improve the overlap with our V2 array, with a total of ~950,000 SNPs. The V4 platform is a fully custom array, including a lower redundancy subset of V2 and V3 SNPs with additional coverage of lower-frequency coding variation, and ~570,000 SNPs. The v5 platform, in current use, is an Illumina Infinium Global Screening Array (~640,000 variants) supplemented with ~50,000 variants of custom content. Samples that failed to reach 98.5% call rate were first re-analyzed, then excluded from the study. Variants were imputed using a 23andMe imputation reference panel that combines the Haplotype Reference Consortium (HRC^6^; 27,165 samples) with an internal 23andMe reference panel of 12,217 whole-genome-sequenced individuals of diverse ancestry drawn from 23andMe research cohorts and public datasets, including the 1000 Genomes Project^7^, GTEx v8^8^, the Human Genome Diversity Project^9^ and the Simons Genome Diversity Project^10^. Both panels were aligned to GRCh38, and together they comprise 85,099,656 variants (76,873,472 SNPs and 8,226,184 indels). Imputed variants Imputed variants with low imputation quality (*r^2^* < 0.50 averaged across batches or a minimum *r^2^* < 0.30), or with evidence of batch effects (p-value < 1.00E-50) were removed. We filtered out variants with minor allele frequency (**MAF**) < 0.1%. Principal components were computed using 63,470 high-quality genotyped variants present in all five genotyping platforms.

A maximal set of unrelated individuals was chosen for the analysis using a segmental identity-by-descent (**IBD**) estimation algorithm.^11^ Individuals were defined as related if they shared more than 700 cM IBD, including regions where the two individuals shared either one or both genomic segments IBD. This level of relatedness (~20% of the genome) corresponds to approximately the minimal expected sharing between first cousins in an outbred population. The 23andMe GWAS pipeline performs linear regression and assumes an additive model for allelic effects^12–16^. Age, sex, the top five principal genotype components in EUR, nine in LAT, and six in AFR, and indicator variables for genotype platforms were applied as covariates. *P*-values were corrected for genomic inflation. Phasing and imputation were performed separately for each genotyping platform. A high-quality phasing panel was constructed from participants of all ancestries with genotype missingness < 5%, using genotyped SNPs that passed the following criteria: MAF ≥ 0.1%, per-variant missingness < 5%, correlation with sequence data > 0.9, allele frequency consistent with gnomAD^17^, and, for the non-pseudoautosomal region of chromosome X, a male heterozygosity test. Indels were excluded. Genotypes were phased with SHAPEIT4 ^18^ using these platform-specific panels and then imputed with Beagle 5^19^ against each reference panel separately, with the results combined.

For the X chromosome, we built separate haplotype graphs for the non-pseudoautosomal region and each pseudoautosomal region. These regions were phased separately. We then imputed males and females together using Minimac2, as with the autosomes, treating males as homozygous pseudo-diploids for the non-pseudoautosomal region.

For tests using imputed data, we use the imputed dosages rather than best-guess genotypes. We imputed HLA allele dosages from SNP genotype data using HIBAG.^20^ We imputed alleles for HLA-A, B, C, DPB1, DQA1, DQB1, and DRB1 loci at four-digit resolution. To test associations between HLA allele dosages and phenotypes, we performed linear regression using the same set of covariates used in the SNP based GWAS. We performed separate association tests for each imputed allele. HLA analysis did not identify any significant signal.

**Multi-marker Analysis of GenoMic Annotation**

To identify independent SNPs and their functional consequences, we utilized the FUMA (v1.3.6a) web-based platform^21^. Independent SNPs were defined as those with a linkage disequilibrium coefficient *r^2^* < 0.10. We used Multi-marker Analysis of GenoMic Annotation [**MAGMA** v1.08;^22^] to perform gene-based analysis. SNPs were mapped to 18,450 protein-coding genes sourced from Ensembl (build 110). We applied a Bonferroni threshold on the total number of genes tested (p-value < 2.71E-6).

**Hi-C coupled Multi-marker Analysis of GenoMic Annotation**

We incorporated GWAS data with chromatin interaction profiles from the human brain using Hi-C coupled MAGMA [**H-MAGMA**^23^]. H-MAGMA assigns non-coding SNPs to genes based on chromatin interactions from fetal brain, adult brain, midbrain neurons, cortical neurons, iPSC-derived neurons, and iPSC-derived astrocytes datasets (<https://github.com/thewonlab/H-MAGMA>). Exonic and promoter SNPs were assigned to genes based on physical position^23^. We applied correction based on the total number of gene-tissue pairs tested (*N_genes_* = 53,418; Bonferroni p-value < 9.36E-07).

**S-PrediXcan**

We used s-predixcan to incorporate genomic results with transcriptomic data and identify specific expression quantitative trait loci-linked genes associated with the subjective effects^24^. This method leverages pre-computed tissue weights from the Genotype-Tissue Expression [**GTEx**^8^] v8 project database to predict transcript levels and evaluates whether these predicted transcripts correlate with subjective effects using a sparse (elastic net) prediction model. We conducted this analysis in 13 brain tissues available through GTEx. We applied a Bonferroni threshold based on the number of genes (*N_genes_* = 2,532-6,744; p-value < 1.97E-5 to 7.41E-6).

**All of Us Cohort and Genetic Data**

Polygenic-score and phenome-wide association analyses were conducted using the All of Us Research Program Controlled Tier CDR v9, Release R6 ^25^. Polygenic-score association analyses were conducted separately among participants assigned to the European, African, and Latin American genetic ancestry groups using the All of Us ancestry prediction resource ^26^. Phenome-wide association analyses were restricted to participants assigned to the European genetic ancestry group. Genetic ancestry principal components were obtained from the All of Us ancestry prediction resource. Participants flagged for relatedness by All of Us were excluded. Participants were additionally required to have available genotype data and complete information for the covariates included in the corresponding analysis. Sex at birth was restricted to participants recorded as female or male.

For the OUD association analyses, age was calculated from year of birth using 2025 as the reference year. The European-like ancestry analytic sample included 280,686 unrelated participants, comprising 7,175 OUD cases and 273,511 controls. The African-like ancestry sample included 87,191 participants, comprising 3,227 OUD cases and 83,964 controls. The Latin-like ancestry sample included 94,535 participants, comprising 2,252 OUD cases and 92,283 controls.

**Electronic Health Record Definition of OUD**

OUD was defined using electronic health record condition data from the All of Us Controlled Tier CDR v9. Participants were classified as OUD cases if they had at least one condition record for which either the source or standardized condition field matched a prespecified OUD-related OMOP concept. Participants without a qualifying condition record were classified as controls.

The following OMOP concept IDs were included in the OUD definition: 438120, 438130, 725281, 1326498, 1568107, 1568111, 44819555, 44820728, 44822989, 44824126, 44826517, 44827668, 44829933, 44829939, 44832247, 44834602, 44835800, 44835804, 44836978, 44836979, 44836982, 45533067, 45542792, 45542793, 45542794, 45542795, 45542796, 45557159, 45557160, 45562007, 45566782, 45566784, 45566785, 45571712, 45571713, 45571714, 45576499, 45576500, 45581409, 45581410, 45581411, 45586193, 45591090, 45591091, 45595854, 45600697, 45605458, 45605459, 45605460, and 45605461.

**Polygenic-Score Construction and Harmonization**

Ancestry-informed polygenic scores (**PGSs**) were constructed for “Like Overall,” “Euphoric,” “Energized,” “Normal,” “Less Pain,” “Nauseated,” “Constipation,” and “Itchy”. For the European-like analyses, posterior variant effect estimates were generated using PRS-CS^27^ with European-like GWAS summary statistics and the European linkage disequilibrium reference panel from the 1000 Genomes Project. For the African- and Latin-like GWAS summary statistics, PRS-CSx^28^ jointly modeled European-like, African-like and Latin-like GWAS summary statistics using the corresponding linkage disequilibrium reference panels from the 1000 Genomes Project ^7^. Ancestry-specific posterior variant effect estimates were used to calculate PGSs in the corresponding All of Us ancestry groups. Additional scores based on meta-analyzed posterior estimates were evaluated separately in the African-like and Latin-like groups (**Table S16**).

Variant weights were harmonized to the All of Us scoring data by matching variants using rsIDs and genomic coordinates and aligning effect alleles. Individual-level scores were calculated using PLINK 2 ^29^ as weighted sums of effect-allele dosages across available variants in the All of Us CDR v9 microarray genotype data. Within each ancestry-stratified analysis, each PGS was standardized to a mean of 0 and a standard deviation of 1.

In the European-ancestry cohort, additional models included an OUD PGS to evaluate whether subjective-effect PGS associations persisted after accounting for polygenic liability to OUD. The OUD PGS was constructed from the Kember et al ^30^. GWAS summary statistics using PRS-CS and the same European linkage disequilibrium reference panel, harmonization, scoring, and standardization procedures used for the European subjective-effect PGSs.

**Additional PheWAS Phenotype-Construction Details**

Phecode X ^31^ phenotypes were generated from ICD codes via electronic health record data using the PheTK package ^32^. A separate PheWAS was performed for each of the eight subjective-effect PGSs. Models were evaluated across 2,122 Phecode X phenotypes.

Participants were classified as cases for a phenotype only if they had at least two qualifying code occurrences. A minimum of 100 cases was required for a phenotype to be tested, and Phecode-specific exclusion criteria were not applied. Age at the last electronic health record event and electronic health record observation length were calculated using PheTK. Participants missing a PGS or any required covariate were excluded.

For each subjective-effect PGS, associations with the phenotypes were estimated using logistic regression adjusted for sex at birth, age at the last electronic health record event, electronic health record observation length, and the first 10 genetic ancestry principal components. Statistical significance was defined separately for each PGS using a Bonferroni-corrected threshold based on the 2,122 phenotypes (p-value < 2.36 x 10-5).

**SUPPLEMENTAL FIGURES**

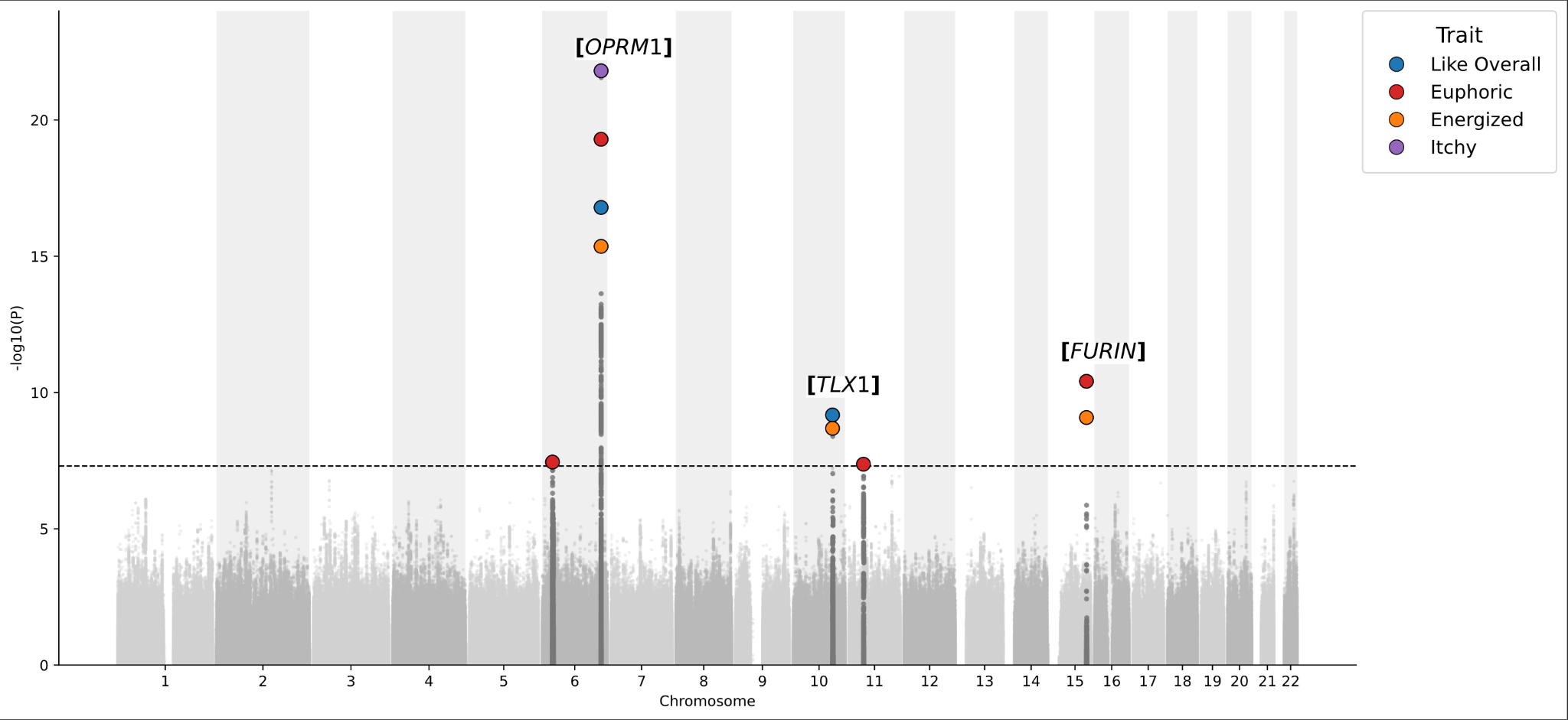

**Figure S1. Genome-wide association results for MTAG**^33^ **in the European-like population.** Each point represents a variant from the GWAS, plotted by chromosomal position on the x-axis and -log₁₀(p-value) on the y-axis. The dashed horizontal line indicates the conventional genome-wide significance threshold (p-value=5.00E-08). The SNP being studied is represented by brackets [], and the dashes represent orders of magnitude (multiples of 10) for how close that SNP is to nearby genes. Gray points show all tested variants, while colored points highlight genome-wide significant loci for specific subjective effect traits at first opioid use.
